# UK Biobank cardiovascular magnetic resonance imaging in 100,000 participants: A unique, globally easily accessible research resource

**DOI:** 10.64898/2026.12.11.26370287

**Authors:** Steffen E. Petersen, Andrew Tyler, Oliver Gray, Lea-Maria Khoueiry, Emma Xue, Elisa Rauseo, Mihir M. Sanghvi, Zahra Raisi-Estabragh, Dorina-Gabriela Condurache, Paul M. Matthews, Wenjia Bai, Alistair A. Young, Steve Garratt, Rory Collins, Stefan K. Piechnik, Naomi E. Allen, Mark Effingham, Mohammed Y. Khanji, Nay Aung, Adam J. Lewandowski, Stefan Neubauer

## Abstract

**Background:** In July 2025, after 11 years, UK Biobank completed multimodality imaging in 100,000 participants from a prospective cohort of 500,000 adults; repeat imaging of about 60,000 is ongoing. We update the cardiovascular magnetic resonance (CMR) methods and describe the cohort to support international use.

**Methods:** Participants attended an imaging visit including a 20-minute 1.5T CMR protocol harmonized across four dedicated imaging centers. We report demographics, cardiovascular disease prevalence/incidence, and expert-reader quality assurance. Image-derived phenotypes (IDPs) were generated using an automatic segmentation pipeline.

**Results:** From April 2014 to July 2025, CMR was attempted in 100,000 participants; the ‘core’ (cardiac volumes) protocol was completed in 94,035 participants. Baseline age was 55.0 ± 7.5 years, and 52.2% were female. Ethnicity was White in 96.2%, Asian or Asian British in 1.2%, Black or Black British in 0.8%, mixed in 0.5%, Chinese in 0.3%, and other in 0.6%. Prevalence/incidence (censor date 31/3/2023) were 2.8%/0.8% for myocardial infarction, 0.8%/0.6% for heart failure, and 3.8%/1.4% for atrial fibrillation. Among 93,961 participants with ≥1 IDP generated, mean LV mass was 85.2±22.0 g and mean LVEF was 59.7±6.3; 6.1% had LVEF ≤50%. The diagnostic image quality ranged from 91.8% for tagging to 99.7% for short-axis cines.

**Conclusions:** UK Biobank demonstrates feasible, standardized, population-scale CMR with consistently high image quality. The resulting dataset is a uniquely rich, globally easily accessible resource for imaging-based cardiovascular population science.

**Clinical Perspective:** *What is New?:*

- This report describes completion of 100,000 initial UK Biobank imaging visits and performance of a harmonized 20-minute CMR protocol across 4 centers.
- The core protocol was completed in 94,035 participants; automated volumetric measures were available in 93,961; expert-reader diagnostic quality was 91.8% to 99.7% across assessed sequences.
- Repeat imaging of approximately 60,000 participants is ongoing.

*What Are the Clinical Implications?:*

- The resource supports large-scale studies of subclinical remodeling and imaging markers of incident cardiovascular disease.
- The 0.2% rate of confirmed potentially serious cardiac or thoracic incidental findings informs future population-imaging governance.
- Generalizability requires caution because participants were predominantly White and less socioeconomically deprived than the wider population.

---

In 2014, UK Biobank began the largest multi-modality imaging study to date, aiming to recruit 100,000 participants from its prospective cohort of 500,000 adults who were aged 40–69 years at their initial non-imaging baseline visit (2006-2010). Cardiovascular magnetic resonance (CMR) forms a central component of this imaging enhancement providing accurate and reproducible assessment of cardiac structure, function and tissue characterization without ionizing radiation.^1^

The rationale and design of the UK Biobank CMR protocol were previously described and include white blood anatomical imaging, cine imaging of both ventricles, tagging for myocardial strain, aortic valve flow, and native T1 mapping, all implemented on identical 1.5T scanners across imaging centres.^2^ Since then, the imaging program has expanded to four dedicated centers, and in 2025, UK Biobank completed 100,000 imaging center visits.

This therefore provides a timely opportunity to present a comprehensive description of the resource relevant to the CMR component: who attended for imaging, how the protocol evolved in practice, how image quality was assured, how often potentially serious cardiac incidental findings were identified, and to illustrate the current potential for researchers globally to interrogate the associations between the rich UK Biobank baseline data and CMR quantitative metrics which can often serve as surrogate markers for the prediction of incident cardiovascular diseases.

We aim to inform researchers wishing to use UK Biobank CMR data, guide others planning large-scale CMR studies, and describe the major translational opportunities, current and future, arising from this uniquely large and comprehensive globally accessible imaging resource.

## Methods

### Study population

UK Biobank is a prospective cohort study of over half a million volunteers aged 40–69 years at recruitment (2006–2010), designed to investigate genetic, lifestyle and environmental determinants of a wide range of diseases. Participants were identified through National Health Service (NHS) registers and attended one of 22 assessment centers across the United Kingdom.

The imaging enhancement invited surviving participants who were willing to be recontacted to travel to their nearest dedicated UK Biobank imaging center to attend an additional 4-5-hour visit comprising brain, cardiac, and body imaging, alongside repeat questionnaires, physical measurements and biological sampling. CMR was performed during this imaging visit.

UK Biobank operates as a research human health data and human tissue bank under approval from the North West Multi-center Research Ethics Committee (reference 21/NW/0157), including approval for imaging. All participants provided written informed consent at recruitment and again at the imaging visit. The study complies with the Declaration of Helsinki.^2^

### Recruitment and clinical variables

Participants were invited to attend the imaging visit by letter or email. Imaging centers opened in Cheadle (2014), Newcastle (2017), Reading (2018), and Bristol (2020). For this analysis, we included all imaging visits up to 09^th^ July 2025 when the 100,000^th^ participant attended an imaging visit, although imaging is continuing at the time of writing with an anticipated ∼105,000 participants attending an imaging visit in total. We report recruitment statistics and participant characteristics at the time of the baseline visit for those who later completed at least the scans required for volumetry (our core CMR protocol) overall (n=94,035) (Table 1, Figure 1-2). Demographics, lifestyle factors and clinical measurements were obtained from questionnaires and physical measurements at the baseline UK Biobank visit between 2006 and 2010.

**Figure 1:**
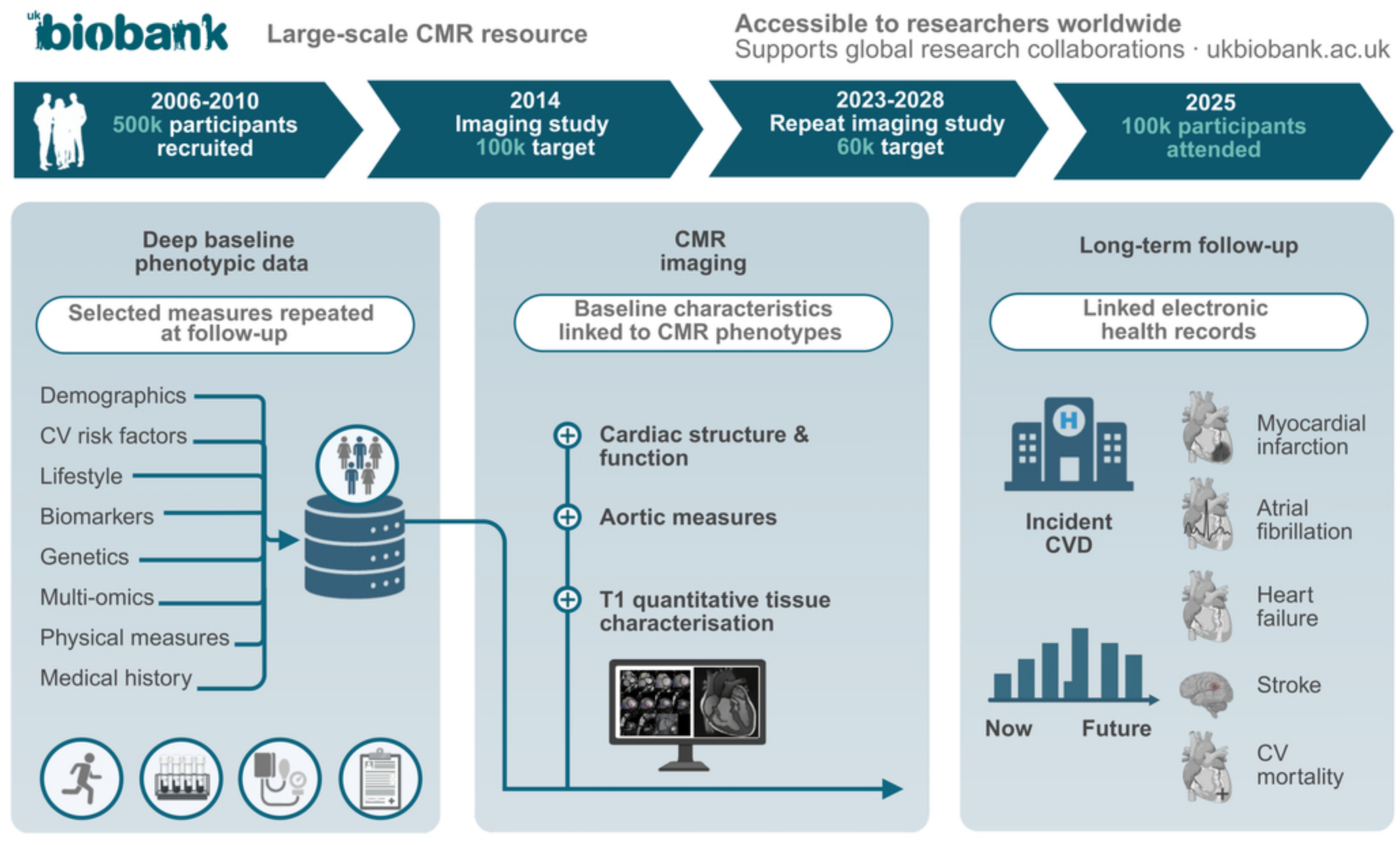
Graphical abstract.

**Figure 2:**
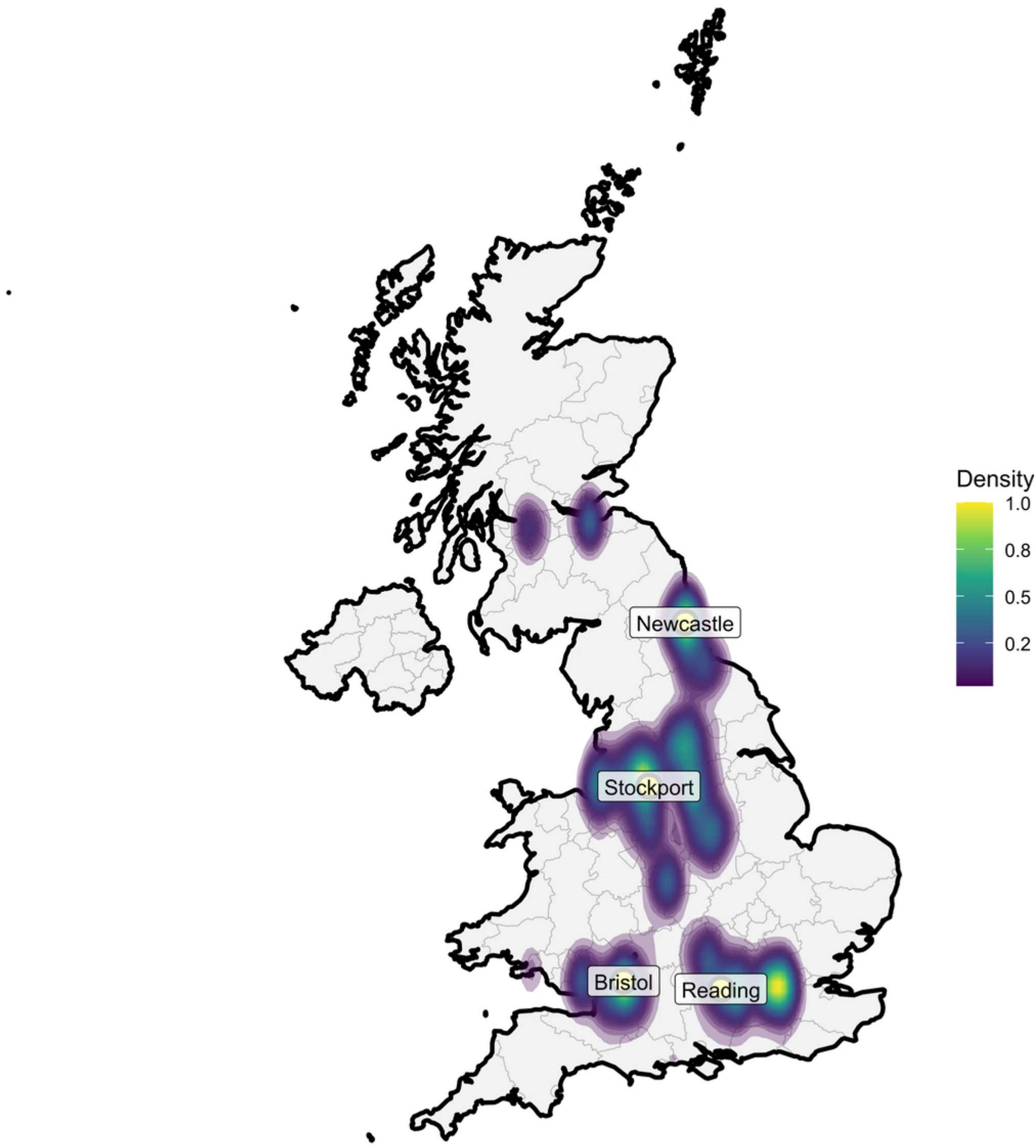
Heatmap of participant home location for participants who completed at least the core CMR protocol. Recruitment hotspots correspond to the locations of initial (non-imaging) assessment centers.

We also report the prevalence and incidence of major cardiovascular conditions anchored to the CMR acquisition (Table 2), such as myocardial infarction, coronary artery disease, heart failure, atrial fibrillation, cardiomyopathy, valvular heart disease, stroke and dementia.

Disease status for these conditions was ascertained from International Classification of Diseases (ICD) codes in linked hospital inpatient and death registry data, together with self-reported conditions where applicable, as outlined in Supplementary Table 1.

### CMR acquisition protocol updates

All CMR examinations were performed on 1.5T MAGNETOM Aera scanners (Siemens Healthineers, Erlangen, Germany) using a standardized 20-minute protocol developed for UK Biobank, as previously described.^2^ All scanners used version D13 of the Siemens Syngo MR software throughout the study. The DOT engine (Siemens Healthineers, Erlangen, Germany) was used to accelerate scan positioning and protocol optimization. The full CMR protocol sequences included in order of acquisition: 1) White-blood anatomical imaging in sagittal, coronal and transverse planes; 2) Cine imaging in 2-, 3– and 4-chamber long-axis views; 3) Short axis cine stack; 4) Native T1 mapping using ShMOLLI (1 midventricular slice until 16^th^ May 2022, since then an additional basal and apical slice); 5) Transverse aortic cine at the level of the pulmonary trunk / right pulmonary artery; 6) Coronal left ventricular outflow tract (LVOT) view cine; 7) Aortic valve flow imaging; 8) Tagging for myocardial strain (acquired up to 16^th^ May 2022, this was discontinued as tissue tracking derived from cine images provides similar information with whole heart coverage). Within the allocated 20 minutes, the radiographers were encouraged to always attempt to complete the core portion of the full CMR protocol (‘core protocol’), consisting of sequences 1-3, to enable full volumetric analysis of cardiac function. Detailed updated sequence parameters (TR, TE, flip angle, spatial and temporal resolution, number of slices, breath-holds and phase-encoding direction) are summarized in Supplementary Table 2.

### CMR exam completeness

The outcome of each CMR exam was evaluated by checking whether image data were available for each sequence/participant. The outcome of each exam was analyzed by counting the number of participants with: ‘any image data’ – at least one image is saved for the participant, i.e. the protocol was started; ‘core protocol’ – image data exists for all localizer scans and all short/long axis cine images; ‘full protocol’ – image data exists for all sequences in the protocol at that time; ‘volumetric measures’ – at least one IDP generated by an automated CMR segmentation pipeline. In the case of an exam in which one or more sequences were not performed, the reason was recorded by the radiographer who performed the scan. The number of instances in which imaging data were available for each sequence was also extracted from the image database.

### Incidental findings

A pilot study of the first 1,000 imaged participants evaluated both routine primary radiologist review and radiographer pre-screening, with systematic follow-up ^3,4^. Based on these results, the latter strategy was adopted with radiographers flagging suspected, potentially serious findings observed during scanning for targeted radiologist review.

Radiographers used predefined criteria to decide whether a suspected incidental finding might be potentially serious (Supplementary Table 3). CMR findings considered potentially serious included: intracardiac masses or thrombus; hemodynamically relevant pericardial effusion; aortic dissection; thoracic aortic aneurysm; central pulmonary embolism; lung, mediastinal or pleural masses above predefined size thresholds; significant pleural effusions; severe ventricular dilatation or dysfunction; severe left ventricular hypertrophy; and severe valvular heart disease.

### Quality assurance

To assess overall image quality across the study period, we implemented a sampling framework in which, for each calendar week in which an imaging center was open, one CMR examination was randomly selected for expert review. Examinations were scored by a panel of five European Association of Cardiovascular Imaging level 3 CMR experts (SEP, NA, MYK, ER, MMS) using a standardized web-based interface^5^. Readers adjudicated whether each sequence was diagnostic for its intended purpose.

### Image-derived phenotypes

All short-axis cine datasets were processed using an automated segmentation pipeline, previously validated against expert manual analysis.^6^ The pipeline segments the left and right atria and ventricles and computes standard volumetric measures at end-diastole and end-systole. In addition, it segments the ascending and descending aortas to calculate area change, which, with pulse pressure, can be displayed as aortic distensibility.

For this report, we have focused on the following key cardiovascular image-derived phenotypes (IDPs): Left ventricular (LV) end-diastolic and end-systolic volumes, LV stroke volume, LV ejection fraction (LVEF), LV mass, LV cardiac output, right ventricular (RV) stroke volume and RV ejection fraction (RVEF), left and right atrial maximum volume (LA Vmax, RA Vmax), left and right atrial ejection fractions (LA EF, RA EF) and ascending (AAo) and descending (DAo) aortic distensibility.

### Statistical analysis

Continuous variables are presented as mean ± standard deviation or median [interquartile range], as appropriate. Categorical variables are summarized as counts and percentages.

## Results

### Recruitment and participant characteristics

Between 30 April 2014 and 9 July 2025, there were 100,000 initial imaging center visits across the four UK Biobank imaging centers (Cheadle, Newcastle, Reading and Bristol). The core CMR protocol was successfully performed in 94,035 imaging visits (94%). Table 1 presents the demographics of participants at the baseline visit in 2006-2010. The mean age was 55.0 ± 7.5 years, with 52.2% being female. The average time from baseline visit to imaging center visit was 12.1 ± 3.3 years. Participants who attended an imaging center visit were less socioeconomically deprived than the general UK population, with a median Townsend deprivation index of –2.6 [-3.9 to –0.4], comparable to the full UK Biobank cohort Townsend deprivation index of –2.1 [-3.6 to 0.6]. The Townsend deprivation index is a composite measure of deprivation which considers unemployment, non-car-ownership, non-home-ownership, and home overcrowding; a higher index indicates greater deprivation. The ethnic composition of participants attending the imaging centers was predominantly White (96.2%), with small proportions of Asian or Asian British (1.2%), Black or Black British (0.8%), mixed (0.5%), Chinese (0.3%) and other ethnic groups (0.6%) (Table 1). Compared with people aged 55–64 years in the 2011 England and Wales census, who were 93.2% recorded as White, people from Asian, Black and other ethnic minorities were under-represented in the imaging cohort. The baseline cardiometabolic risk profiles of participants who completed the core CMR protocol were typical of an older community-based cohort. Mean body mass index was 26.5 ± 4.2kg/m², and mean clinic blood pressure was 135/81 ± 18/10 mmHg. Low– and high-density lipoprotein cholesterol were 3.6 ± 0.8 mmol/L and 1.5 ± 0.4 mmol/L, respectively. Current smoking was relatively uncommon (6.5%), although 33.2% of participants reported being former smokers (Table 1). Diabetes was present in 6.3% of the cohort, HbA1c was 35.0 ± 5.1 mmol/mol, PM2.5 exposure was 9.9 ± 1.1 µg/m^3^, and 2.8% of the cohort had a prevalence of any cancer.

### Prevalence of cardiovascular disease at the time of CMR imaging

Despite the additional selection associated with attendance for imaging, a substantial burden of cardiovascular disease was present among participants who completed the core CMR protocol (Table 2). Among those with at least core CMR protocol imaging: 2,656 participants (2.8%) had a history of myocardial infarction; 6,342 (6.7%) had ischemic heart disease; 751 (0.8%) had a diagnosis of heart failure; 3,620 (3.8%) had atrial fibrillation or flutter; 290 (0.3%) had non-ischemic cardiomyopathy; 948 (1.0%) had clinically recognized left valvular heart disease. These figures demonstrate that the CMR imaging cohort includes a meaningful number of people with prevalent cardiovascular disease, alongside a much larger group free from diagnosed disease at the time of scanning.

### Incidence of cardiovascular disease after CMR imaging

Since imaging, the cardiovascular disease burden has continued to grow and will continue to grow substantially (Table 2), although there is a delay between event occurrence and data availability, with an additional 3,000 cases of myocardial infarction expected by 2030.^7^ The most common incident cardiovascular disease among those who received at least core CMR protocol imaging was ischemic heart disease with 1,555 (1.7%) cases. 711 (0.8%) participants had incident myocardial infarctions; 533 (0.6%) participants had incident heart failure; 1,285 (1.4%) participants had incident atrial fibrillation or flutter; 106 (0.1%) had non-ischemic cardiomyopathy, and 658 (0.7%) had left valvular heart disease.

### Completeness of CMR data and protocol adherence

CMR was planned for every imaging center visit. Of 100,000 imaging center visits, 94,035 resulted in successful completion of at least the core CMR protocol, and 93,961 participants have volumetric CMR measures available. Full results are detailed in Table 3. The difference between visits and completed CMR examinations reflects CMR exams that were not attempted or were aborted; the most common reasons recorded by our radiographic team were failure of MRI safety screening (1,618 (1.6%) participants) and claustrophobia (1,606 (1.6%) participants).

### Incidental cardiac findings

Radiographers flagged 433 (0.4%) of the CMR examinations for suspected potentially serious cardiac or thoracic incidental findings. After radiologist review, 220 (0.2%) participants were found to have at least one potentially serious cardiac incidental finding warranting feedback. The proportion of scans flagged by radiographers for suspected cardiac incidental findings remained low throughout.

The CMR protocol was not optimized for valvular assessment. However, heart valve abnormalities were the most common category, present in 108 participants (49.1% of findings), with other more frequent findings including thoracic aortic aneurysm ≥5 cm (28 participants, 12.7% of findings) and severe left or right ventricular dilatation or dysfunction (19, 8.6% of findings). Severe left ventricular hypertrophy was reported in 16 participants (7.3% of findings). Potentially malignant or otherwise clinically important thoracic masses were also identified, including lung masses (11 participants, 5.0% of findings), mediastinal masses (13, 5.9% of findings) and pleural masses (5, 2.3% of findings). Smaller numbers of participants had findings not on the pre-defined list of conditions, including pulmonary artery aneurysm (5, 2.3% of findings), any cardiac aneurysm (5, 2.3% of findings), shunts or congenital cardiac defects (5, 2.3% of findings), or marked left or right atrial dilatation (18, 8.2% of findings).

### Quality assurance and control

Expert reader-based quality control was performed on a random sample of examinations selected at a rate of one CMR study per open week per imaging center. In total, 1,268 exams were scored by a panel of five European Association of Cardiovascular Imaging level 3 CMR experts for sequence-specific image quality and diagnostic adequacy, using a bespoke web application. Detailed reader scores will be reported separately; in general, the core CMR protocol cine sequences were judged to be of sufficient quality for standard volumetric analysis in most sampled examinations (Table 3, Figure 3).

**Figure 3:**
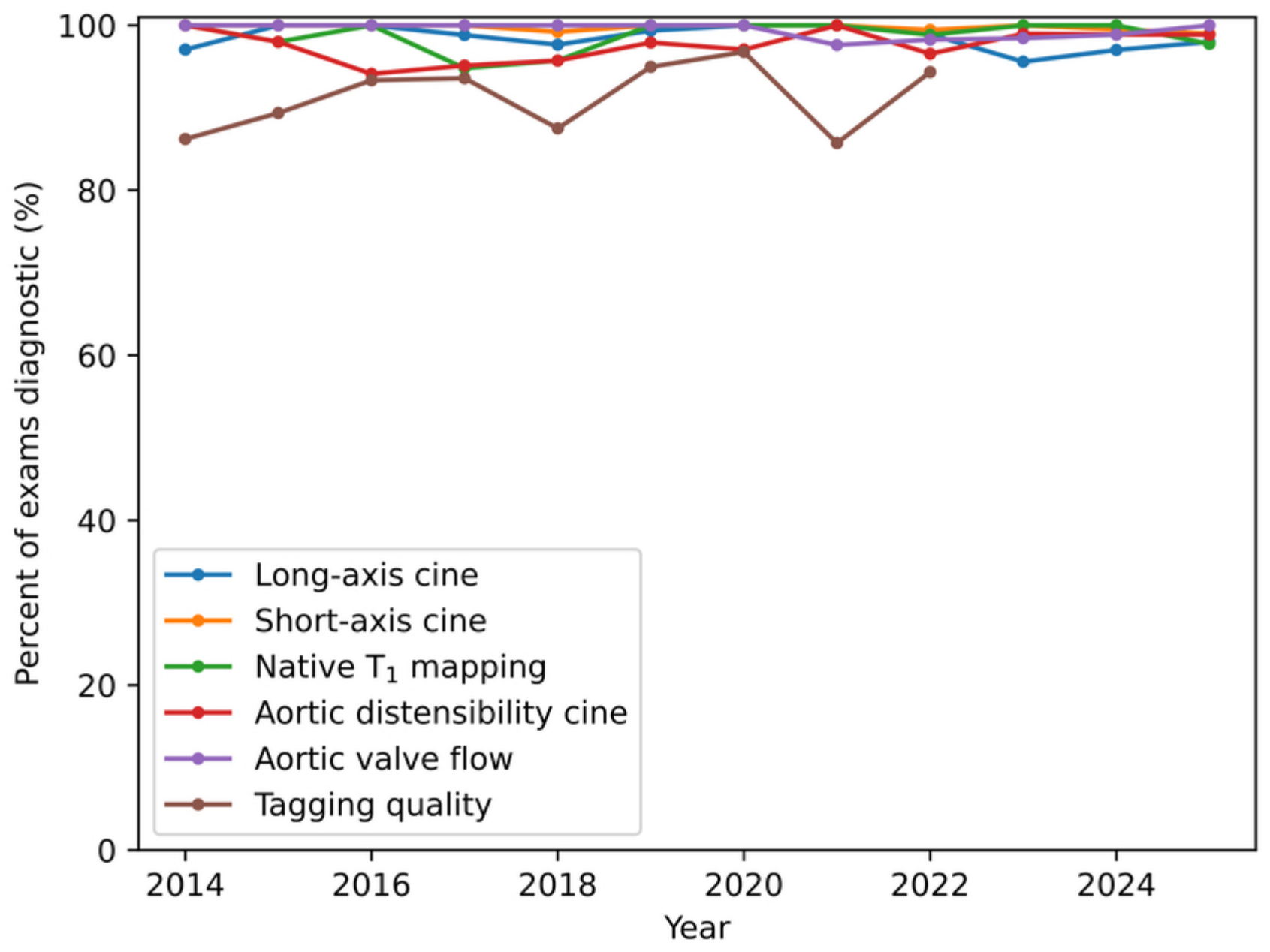
Expert reader quality control (QC) of CMR imaging. Year-average image acceptability (diagnostic-quality) is plotted for each sequence. Note the relatively lower acceptability of myocardial tagging, which was discontinued in 2022.

### Association of exposures and image-derived cardiac phenotypes

The distribution of automated cardiac IDPs is summarized in Table 4. Among the 93,961 imaging center visits with at least one IDP recorded, the mean LV stroke volume was 86.1±19.2 mL, with modest variation across centers (range of site-specific means 84.2–88.1 mL). Mean LVEF was 59.7 ± 6.3%, and mean LV cardiac output was 5.4 ± 1.2 L/min. Mean LV mass was 85.2 ± 22.0 g. RV stroke volume and ejection fraction were 87.8 ± 20.5 mL and 57.3 ± 6.3%, respectively.

When LVEF was categorized across all participants with available IDPs, 93.8% had normal ejection fraction (LVEF >50%), 5.3% had borderline/mildly reduced ejection fraction (LVEF 40–50%), and 0.8% had clearly reduced ejection fraction (LVEF <40%). The distribution of LVEF by imaging year and center appeared broadly stable over time, with no evidence of systematic drift despite site expansion.

The relationships between longitudinal changes in blood pressure and CMR IDPs were assessed to illustrate a potential exploration using CMR data. Longitudinal blood pressure changes, defined separately for systolic and diastolic blood pressure, were calculated by:

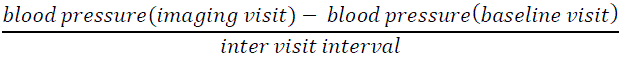

Figure 4 and Supplementary Table 4 illustrate the direction and univariate effect size of longitudinal blood pressure change and CMR relationships. Systolic blood pressure changes exhibited a positive relationship with ejection fractions from both ventricles and the right atrium. In contrast, diastolic blood pressure changes were associated with only negative significant relationships with CMR IDPs. The largest effect size for systolic blood pressure increase was a negative relationship with aortic distensibility. The largest negative effect size for diastolic blood pressure increase was with LV stroke volume and end-systolic volume.

**Figure 4:**
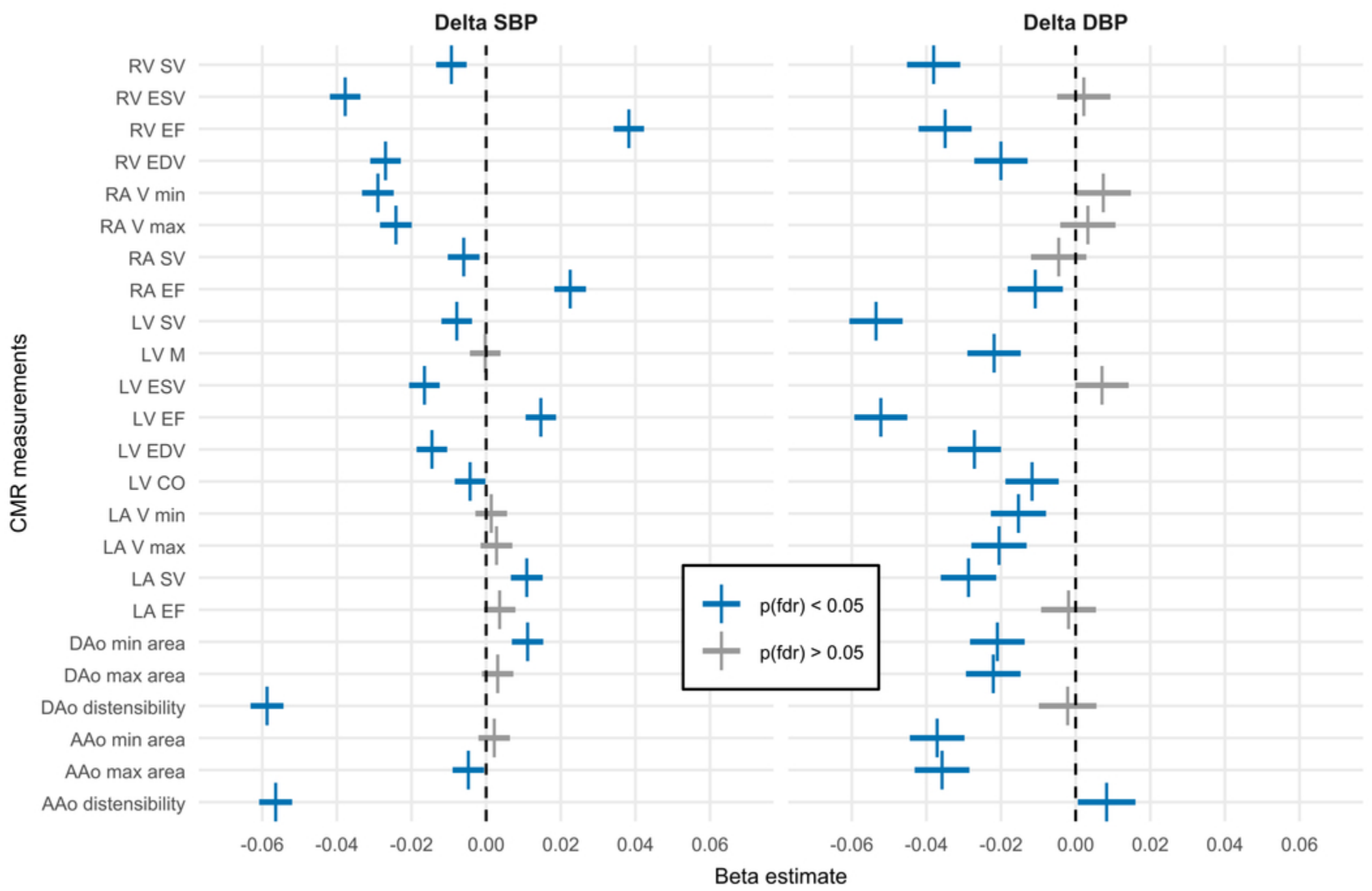
Beta estimates describing the univariate association between the annualized change in blood pressure between participant baseline visit and imaging visit and CMR measures. Horizontal bars depict the lower and upper 95% confidence intervals for each estimate. RV=right ventricle/ventricular; RA=right atrium/atrial; LV=left ventricle/ventricular; LA=left atrium/atrial; WT=wall thickness; LV M=LV mass; LV CO=LV cardiac output; ESV=end-systolic volume; EDV=end-diastolic volume; EF=ejection fraction; AAo=ascending aorta; DAo=descending aorta; DBP=diastolic blood pressure; SBP=systolic blood pressure; Delta = blood pressure imaging visit – blood pressure baseline visit / time interval between visits.

## Discussion

In this report, we describe the characteristics of the UK Biobank CMR imaging study after completion of its 100,000 multimodality imaging visits. We show that large-scale, standardized CMR imaging is feasible in a national population cohort, with high levels of protocol adherence, robust automated derivation of cardiac phenotypes, and a low yield of potentially serious cardiac incidental findings.

### Feasibility of large-scale CMR in population science

The original CMR protocol paper for UK Biobank set out an ambitious goal: to acquire high-quality CMR data in 100,000 participants using a harmonized 20-minute protocol across dedicated imaging centres.^2^ The present work demonstrates that this goal has now been achieved in practice.

Compared with earlier population-based CMR cohorts such as the Multi-Ethnic Study of Atherosclerosis (MESA; ∼5,000 participants) and other regional or single-center studies, the scale of UK Biobank CMR is between 20x and 100x larger.^1^ Having overcome the logistical challenges of realizing this program, this scale enables precise characterization of cardiovascular structure and function across diverse risk-factor profiles, with particular value for identifying pre-clinical remodeling, understanding pathways to future disease, and studying variation among participants with and without established cardiovascular disease. It underpins a growing number of imaging-based genetic and epidemiological analyses.

### Participant characteristics and representativeness

The imaging cohort is less socioeconomically deprived than the general UK population^7^ and, by design, older, reflecting both the original UK Biobank recruitment and additional recruitment bias for the imaging enhancement. Cardiometabolic risk factor levels and the prevalence of prior cardiovascular disease are consistent with this profile: obesity is common but not extreme, diabetes is present in around 6% of participants, and there is a non-trivial burden of established coronary artery disease, myocardial infarction and atrial fibrillation (Table 2), enabling case-control studies of cardiac remodeling in common cardiovascular conditions.

Asian, Black and other ethnic minority groups collectively account for fewer than 4% of imaging participants, reflecting both the original UK Biobank sampling timeframe and the geographic locations of imaging centers. However, with over 3,000 imaged participants from these ethnic minorities, UK Biobank provides CMR scans for more individuals than other cohorts that focused on such groups (such as MESA). However, undoubtedly, there would be value in including imaging in population cohorts from other parts of the world in order to support robust generalization of imaging-related findings^8,9^.

### Yield and implications of incidental cardiac findings

The radiographer-led incidental findings pathway was designed to balance the risk of missed serious diagnoses against unnecessary investigation of ultimately non-serious findings, while remaining feasible for a population-scale imaging program. Our results suggest that this approach is pragmatic: only around 0.4% of all imaging visits were flagged for suspected, potentially serious cardiac or thoracic findings, and approximately 0.2% of participants had a potentially serious cardiac finding confirmed, which was fed back to the participant and their general practitioner.

### Image quality, automated phenotyping and scalability

Random expert review of images demonstrated robust image quality. Although detailed quality assurance metrics are beyond the scope of this report, the plausibility and stability of distributions of key measures across sites, such as LVEF, indicate that image quality has been sufficient for robust automated phenotyping at scale.

The automated cardiac image analysis pipeline and related analysis tools have already enabled machine-learning-based extraction of hundreds of cardiac and aortic imaging traits in subsets of the cohort but without human– or machine-learning-based quality control supporting phenome-wide association studies and multiorgan imaging analyses.^10,11^ The present results extend this work to the entire CMR imaging cohort, demonstrating that automated ventricular volumes, ejection fractions and LV mass can be derived with minimal site-to-site variation. Selection into the imaging substudy may favor participants who are healthier than the wider UK Biobank cohort at the time of imaging. Reweighting using population-based data, such as the Health Survey for England, could help address measured differences in sociodemographic and health characteristics, although residual selection bias may remain. This creates opportunities to define sex-, age-, and body size-specific reference ranges for CMR phenotypes using sample sizes that far exceed those of previous reference studies, which have typically involved tens to low hundreds of participants.^12–15^ The research community may develop and apply at scale automated pipelines of additional CMR IDPs of interest, such as markers of diastolic function (E/A ratio), volume overload (inferior vena cava diameter), myocardial strain, and valvular phenotypes (mitral valve prolapse, aortic regurgitation).

### Clinical interpretation of cardiac phenotypes

The mean LVEF of around 60% and RVEF of 57% are in line with expectations for this community-based sample without systematic exclusion of people with cardiovascular disease. However, the finding that approximately 6% of participants with IDPs have LVEF ≤50%, including almost 1% with LVEF <40%, highlights that a sizeable minority of this community cohort have impaired systolic function. Many of these individuals may not have a prior clinical diagnosis of heart failure or cardiomyopathy, creating a rich substrate for future work on subclinical ventricular dysfunction, its determinants and its prognostic significance.

Similarly, the described incidence (post-imaging visit occurrence) of ischemic heart disease, atrial fibrillation, valvular disease, myocardial infarction, and heart failure within the CMR cohort underscores the potential of automated CMR phenotypes to refine risk stratification. Incident disease and mortality data are updated annually through linked hospital inpatient data and death records and are expected to grow significantly as the cohort ages.

### Strengths and limitations

Key strengths of this work include its scale and standardization. This is by far the largest harmonized CMR multi-center cohort reported to date, with imaging acquired on identical scanners using a consistent protocol. Integration with rich genotyping and phenotyping is a major further advantage: the CMR data are linked to detailed questionnaires, physical measurements, laboratory tests, and long-term health outcomes, enabling multidimensional analyses that span from molecular to clinical endpoints. In addition, systematic quality assurance and automated analysis, using centralized procedures and validated pipelines, allow reproducible, scalable derivation of imaging traits, facilitating the reuse of the data by investigators with a wide range of expertise.

Some limitations should be considered. The absence of certain clinically important sequences, such as late gadolinium enhancement and stress perfusion imaging, limits the direct assessment of focal myocardial scar and inducible ischemia, although novel AI-based approaches, such as the virtual native enhancement method,^16,17^ may yield virtual late enhancement images in the near future. The analyses presented here are descriptive and do not exploit the full potential of the longitudinal linkage and genetic data.

### Opportunities and future directions

Completion of the 100,000 UK Biobank imaging study visits is a milestone in medical research, and it opens multiple avenues for further work. First, comprehensive normative reference ranges for CMR phenotypes across age, sex, body size and ethnicity can now be derived, with sufficient precision to examine subtle deviations and their clinical implications. Second, integration of CMR IDPs with other organ imaging (brain, abdominal organs, carotid arteries) will enable multiorgan systems biology analyses, as already illustrated in heart-brain-liver studies using earlier (partial) imaging data releases.^10,11^ Third, as automated segmentation and quality control algorithms continue to improve, additional phenotypes – including regional function, strain, tissue characteristics, and atlas-based cardiac shape and motion – can be extracted at scale. Fourth, UK Biobank’s large sample size and prospective design, enhanced by comprehensive linkage to health records, will continue to add value as the cohort ages and the number of incident events rises. Fifth, imaging genomics allows investigation of novel gene-lifestyle-disease interactions. Sixth, a repeat imaging study began in 2023 to re-image at least 60,000 of these participants at least 2 years after their initial scans, with a second repeat study (third imaging visit) piloted in 2026. This will offer significant opportunities to study phenotypic changes, which likely are more powerful measures/predictors of disease than static single-time-point measurements, their significance for disease development, and the lifestyle and genetic factors that influence them.

In conclusion, UK Biobank demonstrates feasible, standardized, population-scale CMR with consistently high image quality. The resulting dataset is a uniquely rich, globally easily accessible resource for imaging-based cardiovascular population science.

## Acknowledgments

We would like to thank all the participants and staff involved in planning, collection, and analysis, including core lab analysis of the CMR imaging data.

## Data availability statement

This project was not conducted under a specific UK Biobank access application and was done as part of UK Biobank’s core data processing to improve the resource. All researchers must follow the application process and meet the approval criteria outlined by UK Biobank. For more details on the access procedure, see the UK Biobank website: http://www.ukbiobank.ac.uk/register-apply.

A PDF ‘print out’ of the full CMR scan protocol will be made available on reasonable request.

## References

1. Petersen SE, Matthews PM, Bamberg F, Bluemke DA, Francis JM, Friedrich MG, Leeson P, Nagel E, Plein S, Rademakers FE, et al. Imaging in population science: cardiovascular magnetic resonance in 100,000 participants of UK Biobank – rationale, challenges and approaches. J Cardiovasc Magn Reson. 2013;15:46. doi: 10.1186/1532-429X-15-46

2. Petersen SE, Matthews PM, Francis JM, Robson MD, Zemrak F, Boubertakh R, Young AA, Hudson S, Weale P, Garratt S, et al. UK Biobank’s cardiovascular magnetic resonance protocol. J Cardiovasc Magn Reson. 2016;18:8. doi: 10.1186/s12968-016-0227-4

3. Gibson LM, Littlejohns TJ, Adamska L, Garratt S, Doherty N, Group UKBIW, Wardlaw JM, Maskell G, Parker M, Brownsword R, et al. Impact of detecting potentially serious incidental findings during multi-modal imaging. Wellcome Open Res. 2017;2:114. doi: 10.12688/wellcomeopenres.13181.3

4. Littlejohns TJ, Holliday J, Gibson LM, Garratt S, Oesingmann N, Alfaro-Almagro F, Bell JD, Boultwood C, Collins R, Conroy MC, et al. The UK Biobank imaging enhancement of 100,000 participants: rationale, data collection, management and future directions. Nat Commun. 2020;11:2624. doi: 10.1038/s41467-020-15948-9

5. Chadalavada S, Rauseo E, Salih A, Naderi H, Khanji M, Vargas JD, Lee AM, Amir-Kalili A, Lockhart L, Graham B, et al. Quality control of cardiac magnetic resonance imaging segmentation, feature tracking, aortic flow, and native T1 analysis using automated batch processing in the UK Biobank study. Eur Heart J Imaging Methods Pract. 2024;2:qyae094. doi: 10.1093/ehjimp/qyae094

6. Bai W, Sinclair M, Tarroni G, Oktay O, Rajchl M, Vaillant G, Lee AM, Aung N, Lukaschuk E, Sanghvi MM, et al. Automated cardiovascular magnetic resonance image analysis with fully convolutional networks. J Cardiovasc Magn Reson. 2018;20:65. doi: 10.1186/s12968-018-0471-x

7. Allen NE, Lacey B, Lawlor DA, Pell JP, Gallacher J, Smeeth L, Elliott P, Matthews PM, Lyons RA, Whetton AD, et al. Prospective study design and data analysis in UK Biobank. Sci Transl Med. 2024;16:eadf4428. doi: 10.1126/scitranslmed.adf4428

8. Hesse K, Aung N, Petersen SE, Siripanthong B, Captur G, Yeo KK, Friedrich MG, Jaddoe VWV, Dorr M, Pischon T, et al. Systematic Review of International Population Studies With Cardiac Magnetic Resonance and Genomics Research Data (“Imagenomics”). JACC Cardiovasc Imaging. 2026;19:752–767. doi: 10.1016/j.jcmg.2026.01.007

9. Roy R, Salatzki J, Condurache DG, Ristic M, Lewandowski AJ, Raisi-Estabragh Z. The global landscape of contemporary longitudinal cohorts for cardiovascular research: a systematic review. Int J Epidemiol. 2026;55. doi: 10.1093/ije/dyag241

10. Bai W, Suzuki H, Huang J, Francis C, Wang S, Tarroni G, Guitton F, Aung N, Fung K, Petersen SE, et al. A population-based phenome-wide association study of cardiac and aortic structure and function. Nat Med. 2020;26:1654–1662. doi: 10.1038/s41591-020-1009-y

11. McCracken C, Raisi-Estabragh Z, Veldsman M, Raman B, Dennis A, Husain M, Nichols TE, Petersen SE, Neubauer S. Multi-organ imaging demonstrates the heart-brain-liver axis in UK Biobank participants. Nat Commun. 2022;13:7839. doi: 10.1038/s41467-022-35321-2

12. Aung N, Bartoli A, Rauseo E, Cortaredona S, Sanghvi MM, Fournel J, Ghattas B, Khanji MY, Petersen SE, Jacquier A. Left Ventricular Trabeculations at Cardiac MRI: Reference Ranges and Association with Cardiovascular Risk Factors in UK Biobank. Radiology. 2024;311:e232455. doi: 10.1148/radiol.232455

13. Petersen SE, Aung N, Sanghvi MM, Zemrak F, Fung K, Paiva JM, Francis JM, Khanji MY, Lukaschuk E, Lee AM, et al. Reference ranges for cardiac structure and function using cardiovascular magnetic resonance (CMR) in Caucasians from the UK Biobank population cohort. J Cardiovasc Magn Reson. 2017;19:18. doi: 10.1186/s12968-017-0327-9

14. Raisi-Estabragh Z, Szabo L, McCracken C, Bulow R, Aquaro GD, Andre F, Le TT, Sucha D, Condurache DG, Salih AM, et al. Cardiovascular Magnetic Resonance Reference Ranges From the Healthy Hearts Consortium. JACC Cardiovasc Imaging. 2024;17:746–762. doi: 10.1016/j.jcmg.2024.01.009

15. Ricci F, Aung N, Gallina S, Zemrak F, Fung K, Bisaccia G, Paiva JM, Khanji MY, Mantini C, Palermi S, et al. Cardiovascular magnetic resonance reference values of mitral and tricuspid annular dimensions: the UK Biobank cohort. J Cardiovasc Magn Reson. 2020;23:5. doi: 10.1186/s12968-020-00688-y

16. Zhang Q, Burrage MK, Lukaschuk E, Shanmuganathan M, Popescu IA, Nikolaidou C, Mills R, Werys K, Hann E, Barutcu A, et al. Toward Replacing Late Gadolinium Enhancement With Artificial Intelligence Virtual Native Enhancement for Gadolinium-Free Cardiovascular Magnetic Resonance Tissue Characterization in Hypertrophic Cardiomyopathy. Circulation. 2021;144:589–599. doi: 10.1161/CIRCULATIONAHA.121.054432

17. Zhang Q, Burrage MK, Shanmuganathan M, Gonzales RA, Lukaschuk E, Thomas KE, Mills R, Leal Pelado J, Nikolaidou C, Popescu IA, et al. Artificial Intelligence for Contrast-Free MRI: Scar Assessment in Myocardial Infarction Using Deep Learning-Based Virtual Native Enhancement. Circulation. 2022;146:1492–1503. doi: 10.1161/CIRCULATIONAHA.122.060137

